# The Methylation Deficit Ratio: a folate-inclusive, MMA-free index of combined cobalamin–folate pressure on methionine synthase. Concept and pilot evaluation against the Fedosov combined indicator of vitamin B12 status

**DOI:** 10.64898/2026.12.17.26370390

**Authors:** Anup N. Nillawar, Monika Chavan, Anup Hendre

## Abstract

**Background:** The best-validated summary of vitamin B12 status, the combined indicator cB12 of Fedosov and colleagues, integrates total B12, holotranscobalamin (HoloTC), methylmalonic acid (MMA) and total homocysteine (tHcy), and is adjusted for low folate in order to isolate B12 status. Serum MMA is rarely available in Indian laboratories, and in folate-deficient populations the supply of both co-substrates of methionine synthase, rather than B12 alone, determines remethylation capacity. We propose the Methylation Deficit Ratio, MDR = tHcy ÷ (HoloTC × folate), as an MMA-free index of combined cofactor pressure, and evaluate it against cB12 with explicit treatment of the mathematical coupling that any such ratio carries.

**Methods:** Hospital-based pilot case–control study of 55 adults (25 controls, 13 premature acute myocardial infarction [AMI] ≤45 years, 17 older AMI). Serum tHcy, total B12, HoloTC and folate were measured in all; dried-blood-spot acylcarnitines by flow-injection tandem mass spectrometry (FIA-MS/MS) in all; urinary MMA by gas chromatography–mass spectrometry (GC-MS) in all (detected above the limit of detection in 21 of 55). cB12 was calculated exactly as published: without MMA (Fedosov Table 1, entry 5, three-marker indicator), with and without the folate correction, and, for comparison only, with the DBS C4DC signal in place of MMA. Coupling was addressed in four tiers: (i) no use of MDR to predict tHcy; (ii) a test of the MDR hypothesis free of shared terms (tHcy vs HoloTC × folate); (iii) MDR–cB12 agreement judged against the agreement produced by their shared components alone (permutation baseline); and (iv) external anchors contained in neither index (C3/C2 ratio, urinary MMA).

**Results:** tHcy correlated inversely with HoloTC × folate (Spearman ρ = −0.43 overall; −0.76 [−0.94, −0.29] in premature AMI). MDR agreed closely with the three-marker cB12 (ρ = −0.87 [−0.93, −0.76]), beyond the agreement expected from shared terms alone (−0.65; p < 0.001); the excess was significant in premature AMI (p = 0.023) but not in controls (p = 0.16). Quartile classification agreed in 71% of participants (weighted κ = 0.74). Against C3/C2, MDR and cB12 performed equally (ρ = +0.43 and −0.42; difference in |ρ| +0.01 [−0.10, 0.13]). Against urinary MMA, with results below the limit of detection read as negative, both tracked it, cB12 modestly better (+0.46 vs −0.56; difference in |ρ| −0.11 [−0.23, −0.01]); total B12 alone gave −0.49 and matched both composites against C3/C2. The DBS C4DC signal rose with better cobalamin status and did not track C3/C2, behaving as succinylcarnitine rather than methylmalonylcarnitine. The log–log coefficients of tHcy on HoloTC and folate were −0.42 and −0.07, not the −1 and −1 implied by the MDR formula. Without its folate term, MDR was nearly identical to tHcy ÷ HoloTC (ρ = 0.92), the ratio underlying the two-marker cB12, and an MDR built on total B12 instead of HoloTC behaved almost identically (ρ = 0.91).

**Conclusions:** MDR ranks participants much as the published Fedosov indicator does, beyond what their shared ingredients explain, without requiring MMA, and it retains folate as signal where cB12 removes it. It tracks mitochondrial markers about as well as total B12 and slightly less well than cB12, and its formula is a ranking device rather than a kinetic model. These pilot data justify pre-registered testing of MDR in larger, prospective cohorts, not clinical use. In its present form MDR overlaps closely with the two-marker cB12; its claim to describe methylation rather than B12 status requires a methylation end-point (SAM/SAH) and the other methyl donors (betaine, choline, methionine).

## 1. Introduction

No single blood test defines vitamin B12 status. Total serum B12 is cheap but mostly reflects haptocorrin-bound cobalamin that cells cannot take up; holotranscobalamin (HoloTC) is the fraction delivered to tissues through the CD320 receptor; and the substrates of the two cobalamin-dependent enzymes, methylmalonic acid (MMA) for mitochondrial methylmalonyl-CoA mutase and total homocysteine (tHcy) for cytosolic methionine synthase, report function [1–4]. Interpreted one by one, these markers often disagree [3,5].

Fedosov and colleagues resolved part of this problem by combining all four markers into one indicator, cB12 = log_10_[(HoloTC × B12)/(MMA × tHcy)] minus an age term, with cut-points validated against haemoglobin and cognitive score [6–8]. Their 2015 revision added two features central to the present work [6]. First, it provided equations that predict a missing marker from the others, so that a three-marker indicator (3cB12) can be calculated when, for example, MMA has not been measured. Second, it introduced a correction for low serum folate (below 10 nmol/L) that removes the folate-driven rise in tHcy, so that cB12 reflects B12 status alone. cB12 has since been used in clinical work-up, including newborn screening programmes [9]. Fedosov has since extended the framework to model how B12 intake and absorption set the body store and hence cB12; folate does not enter that model either [10].

In populations where folate deficiency is common, as in much of India [11], and where low total B12 and low HoloTC have been linked to coronary artery disease [12,13], removing folate is the right choice for diagnosing B12 deficiency but the wrong one for describing the load on methionine synthase. That enzyme needs methylcobalamin and 5-methyltetrahydrofolate together; a shortfall of either raises tHcy [14–16]. A clinician concerned with remethylation capacity, rather than with B12 deficiency as such, needs an index that keeps folate in. We therefore propose the Methylation Deficit Ratio (MDR), which divides the functional end-point (tHcy) by the product of the two supplies (HoloTC × folate). It needs no MMA, uses markers available on routine immunoassay platforms, and expresses combined, not B12-specific, cofactor pressure.

Any index that contains tHcy correlates with tHcy by construction. Because MDR contains tHcy in its numerator, a naive correlation between MDR and tHcy is largely arithmetic; we therefore quantify it only as a coupling baseline and do not treat it as evidence of performance [17–19]. The present report has four aims: (1) to set out the MDR concept and its biochemical rationale; (2) to address mathematical coupling explicitly; (3) to evaluate MDR against cB12 calculated exactly as published, including the MMA-free three-marker form; and (4) to test both indices against markers of the mitochondrial arm contained in neither, interpreting dried-blood-spot acylcarnitines in the light of current newborn-screening practice [9,20].

## 2. Methods

### 2.1 Participants

This hospital-based pilot case–control study was conducted at Krishna Hospital, Karad (Krishna Vishwa Vidyapeeth, Deemed to be University), Maharashtra, India between January 2025 and mid-2026. The Institutional Ethics Committee approved the study (Ref. No. KVV/IEC/09/2023; Protocol no. 456/2022-2023), and written informed consent was obtained from all participants. Fifty-five adults were enrolled: 25 healthy controls without coronary disease, 13 patients with a first acute myocardial infarction (AMI) at ≤45 years (premature AMI) and 17 with a first AMI at >45 years (older AMI). In every patient, AMI was diagnosed by ischaemic electrocardiographic changes together with a rise in cardiac troponin and/or CK-MB. Exclusion criteria were age below 20 or above 70 years; active infection or inflammatory disease, liver disease, chronic kidney disease, tuberculosis, malignancy, or thyroid or other endocrine disease; pregnancy or lactation; vitamin B12, folic acid, vitamin B6 or multivitamin supplements in the preceding three months; and regular use, before admission, of lipid-lowering drugs, corticosteroids or other drugs known to affect lipid, inflammatory or homocysteine metabolism. Only coded sample identifiers were used in analysis.

### 2.2 Laboratory measurements

Fasting venous blood was collected after an overnight fast; in AMI patients, at the first fasting draw 24 to 72 hours after admission. Serum total B12, HoloTC (Active-B12), folate and tHcy were measured by chemiluminescent microparticle immunoassay (CMIA) on the Abbott Architect platform (Abbott Laboratories, Abbott Park, IL, USA). HoloTC results above the undiluted measuring range (128 pmol/L) were measured after dilution and reported as obtained (seven samples, 140–150 pmol/L). Dried blood spots on Whatman 903 paper were analysed for amino acids and acylcarnitines by non-derivatised flow-injection tandem mass spectrometry (NeoBase 2 kit, PerkinElmer QSight 210 MD; LifeCell International, Chennai), giving propionylcarnitine (C3), acetylcarnitine (C2), the C3/C2 ratio, methionine and the C4DC signal (methylmalonylcarnitine and its isobar succinylcarnitine) [20]. Urinary organic acids were measured by GC-MS after trimethylsilyl derivatisation (Shimadzu GCMS-QP2020); MMA was expressed per creatinine (mmol/mol) [21]. Urine was tested in all 55 participants. In the laboratory’s validation of this method (GCMS-02), MMA (di-TMS derivative) had a limit of blank of 1.62, a limit of detection (LoD) of 2.46 and a limit of quantitation (LoQ) of 6.75 mmol/mol creatinine. MMA was detected at or above the LoD in 21 participants (10 of them at or above the LoQ); it was not detected in 23 and was reported below the LoD in 11, and these 34 results were read as negative for MMA.

### 2.3 Indices

#### Methylation Deficit Ratio

MDR = tHcy (µmol/L) ÷ [HoloTC (pmol/L) × folate (ng/mL)]. Because MDR is a ratio of quantities with units, its numerical value depends on the units chosen; these are fixed as stated. The cofactor product HoloTC × folate was analysed alongside, as the part of MDR that does not contain tHcy. Because ratios and products of skewed variables are themselves skewed, MDR was handled on a log_10_ scale. Its negative, log_10_[(HoloTC × folate) ÷ tHcy], is the equivalent Methylation Index (MI), which, like cB12, is higher when status is better; rank correlations of MI equal those of MDR with the sign reversed. Two variants were calculated to show what each term contributes: the folate-free core, tHcy ÷ HoloTC, which is the ratio underlying the two-marker cB12 [6], and MDR-B12, in which total B12 (pg/mL) replaces HoloTC. Where the two forms are compared, the primary form is called MDR-HoloTC.

#### Fedosov combined indicator

Total B12 was converted to pmol/L (pg/mL ÷ 1.355) and folate to nmol/L (ng/mL × 2.266). Three versions were calculated [6]:

- **cB12, three markers (primary)**. MMA was predicted from the other markers and age using Fedosov Table 1, entry 5: with X = log_10_(B12 × HoloTC / tHcy) and Y = age, log_10_(MMA_theor) = 743.97 − 745.49·(X + 2)/(X + 2.005827) + 6.127 × 10^−5^·Y^2^ − 0.001251·X·Y. 3cB12 = log_10_[(HoloTC × B12)/(MMA_theor × tHcy)] − 3.79/[1 + (age/230)^2.6], corrected as cB12 = (3cB12 − 0.0063)/0.958.
- **cB12, folate-corrected**. When folate was <10 nmol/L, Δfolate = 1.1·e^(−folate/3) was added (Fedosov equations 3–4), removing the folate-associated component of tHcy.
- **cB12, four markers with DBS surrogate (comparison only)**. Equation 1 with the DBS C4DC signal in place of serum MMA.

**Table 1.** Participant characteristics, one-carbon markers and indices.

| **Variable** | **Controls (n = 25)** | **Premature AMI (n = 13)** | **Older AMI (n = 17)** | **KW p** |
|---|---|---|---|---|
| Age, years | 35 [31–40] | 39 [30–41] | 55 [53–60] | <0.001 |
| Male sex, n (%) | 16 (64) | 11 (85) | 12 (71) | 0.41<sup>a</sup> |
| BMI, kg/m<sup>2</sup> | 23.8 [21.4–24.8] | 28.2 [23.7–32.1] | 23.8 [22.7–26.7] | 0.067 |
| tHcy, µmol/L | 12.4 [7.9–20.4] | 13.8 [9.7–19.8] | 15.0 [8.7–21.9] | 0.88 |
| Total B12, pg/mL | 205 [123–248] | 192 [117–726] | 194 [112–427] | 0.89 |
| HoloTC, pmol/L | 37.8 [31.3–60.7] | 34.1 [19.5–93.6] | 42.1 [18.4–84.9] | 0.99 |
| Folate, ng/mL | 3.4 [2.9–5.1] | 2.6 [1.9–4.0] | 3.0 [2.1–5.3] | 0.40 |
| C3/C2 ratio (DBS) | 0.170 [0.120–0.240] | 0.150 [0.130–0.180] | 0.160 [0.110–0.210] | 0.85 |
| Urinary MMA, mmol/mol creatinine<sup>b</sup> | 6.56 [5.49–7.50]; 9/25 | 3.61 [3.01–5.53]; 4/13 | 7.54 [6.25–11.30]; 8/17 | 0.37 |
| HoloTC × folate | 149 [86–200] | 79 [45–406] | 116 [57–254] | 0.74 |
| MDR-HoloTC | 0.078 [0.046–0.209] | 0.239 [0.026–0.334] | 0.108 [0.031–0.561] | 0.81 |
| MDR-B12 (total B12 in place of HoloTC) | 0.019 [0.014–0.028] | 0.037 [0.004–0.053] | 0.023 [0.006–0.172] | 0.87 |
| tHcy ÷ HoloTC (MDR without folate) | 0.290 [0.174–0.504] | 0.534 [0.082–0.711] | 0.299 [0.104–1.010] | 0.93 |
| cB12, three markers (MMA predicted) | −0.48 [−1.10 to −0.07] | −0.72 [−1.28 to 1.15] | −0.56 [−1.50 to 0.94] | 0.96 |
| cB12, folate-corrected | −0.31 [−0.95 to 0.04] | −0.46 [−1.17 to 1.15] | −0.47 [−1.19 to 0.94] | 0.97 |
| Predicted MMA, µmol/L | 0.24 [0.20–0.30] | 0.27 [0.13–0.35] | 0.27 [0.16–0.44] | 0.87 |

Median [IQR]. <sup>a</sup> Exact test. <sup>b</sup> Median [IQR] of values at or above the limit of detection (2.46 mmol/mol creatinine); number detected/number tested. p by Kruskal–Wallis test with results below the limit of detection ranked lowest. MDR units: µmol/L ÷ (pmol/L × ng/mL). MDR-B12 units: µmol/L ÷ (pg/mL × ng/mL); tHcy ÷ HoloTC: µmol/L ÷ pmol/L.

Fedosov categories were applied: probable deficiency < −2.5; possible deficiency −2.5 to −1.5; low B12 −1.5 to −0.5; adequate −0.5 to 1.5; elevated > 1.5 [6]. All formulas are implemented as live spreadsheet formulas in Supplementary Workbook S2, which reproduces the analysis values.

##### Box 1. Indices used in this study: equation, logic and use

| **Index** | **Equation and units** | **What it measures and why** | **Use in this study** |
|---|---|---|---|
| Unit conversions | Total B12 (pmol/L) = pg/mL ÷ 1.355; folate (nmol/L) = ng/mL × 2.266 | Fedosov’s equations were derived in molar units | Applied before every cB12 calculation |
| Cofactor product | HoloTC (pmol/L) × folate (ng/mL) | Combined supply of the two co-substrates of methionine synthase, cobalamin delivered to cells and folate. It is low when either vitamin is low and lowest when both are. | Tests the premise of MDR without a shared term (tHcy against the product). Low cofactor supply = below the control 25th percentile (86). |
| Methylation Deficit Ratio (MDR; MDR-HoloTC where compared with MDR-B12) | MDR = tHcy (µmol/L) ÷ [HoloTC (pmol/L) × folate (ng/mL)] | The functional end-point of methionine synthase over the combined supply of its co-substrates. MDR is high when tHcy is high for the supply available. It keeps folate as part of the signal. It is a ranking index: its value depends on the units, which are fixed. | Ranks participants by remethylation pressure; compared with cB12 and with external anchors. Not used to predict tHcy, which it contains. |
| Methylation Index (MI) | MI = log<sub>10</sub>[(HoloTC × folate) ÷ tHcy] = −log<sub>10</sub> MDR | MDR on a log scale, turned the other way up so that, like cB12, higher values mean better status. The log removes the skew of a ratio, and further terms can be added as weighted log components. | Same ranking as MDR; the preferred form for parametric analysis and for extending the index. |
| Folate-free core (basis of 2cB12) | tHcy (µmol/L) ÷ HoloTC (pmol/L) | MDR without its folate term; the inverse of the ratio on which Fedosov’s two-marker cB12 (2cB12) is built. | Shows how much the folate term adds to MDR. |
| MDR-B12 | tHcy (µmol/L) ÷ [total B12 (pg/mL) × folate (ng/mL)] | MDR with total B12 in place of HoloTC. Total B12 is less affected than HoloTC by antibody-bound transcobalamin and by rapid cellular uptake in young people. | Sensitivity form; shows whether the choice of the cobalamin term matters. |
| cB12, four markers (reference form) | cB12 = log<sub>10</sub>[(HoloTC × B12) ÷ (MMA × tHcy)] − 3.79 ÷ [1 + (age/230)^2.6]; HoloTC and B12 in pmol/L, MMA and tHcy in µmol/L, age in years | Supply (HoloTC, total B12) above the line, function (MMA, tHcy) below it, on a log scale. Good supply with low MMA and tHcy gives a high value; poor supply with raised MMA and tHcy gives a negative value. The age term removes the rise of MMA and tHcy with age. Folate is not in the formula. | Not calculable directly, because serum MMA was not measured. The base for the three versions below. |
| Predicted MMA (Fedosov 2015, Table 1, entry 5) | X = log<sub>10</sub>(B12 × HoloTC ÷ tHcy); log<sub>10</sub> MMA = 743.97 − 745.49·(X + 2) ÷ (X + 2.005827) + 6.127 × 10<sup>-5</sup>·age<sup>2</sup> − 0.001251·X·age | Estimates the MMA expected for a person of that age, given his or her B12, HoloTC and tHcy. Derived from 5,211 people in whom all four markers were measured. MMA is an input to cB12; only its missing value is estimated. | Stands in for serum MMA. |
| cB12, three markers (primary) | Four-marker formula with predicted MMA, then cB12 = (3cB12 − 0.0063) ÷ 0.958 | The rescaling puts the three-marker value on the four-marker scale. A predicted MMA adds about 0.2 cB12 units of uncertainty. | Primary cB12 in all analyses; Fedosov categories. |
| cB12, folate-corrected | cB12 + 1.1·e^(−folate/3), folate in nmol/L; applied only when folate < 10 nmol/L (about 4.4 ng/mL) | Low folate raises tHcy without any lack of B12, which would make cB12 falsely low. The correction adds back the part of the tHcy rise expected from low folate. It removes the influence of folate; it gives folate no weight. | Sensitivity version; shows how much of the MDR–cB12 agreement is carried by folate. |
| cB12 with DBS C4DC (comparison only) | Four-marker formula with DBS C4DC (µmol/L) in place of serum MMA | Tests whether the dried-blood-spot signal can stand in for MMA. In adult blood the C4DC peak is mostly succinylcarnitine, which tandem MS cannot separate from methylmalonylcarnitine. | First test of this substitution, to our knowledge. It added nothing (ρ = 0.96 with the three-marker cB12) and was not used further. |
| Fedosov categories | Probable deficiency < −2.5; possible deficiency −2.5 to −1.5; low B12 −1.5 to −0.5; adequate −0.5 to 1.5; elevated > 1.5 | Cut-points set from the distribution of cB12 in the derivation data. | Classification of B12 status. |
| HoloTC molar share | HoloTC (pmol/L) ÷ total B12 (pmol/L) × 100 | The proportion of serum B12 carried on transcobalamin, the form cells can take up. A low share with a high total B12 means that B12 is carried mostly on haptocorrin, which cells cannot use. | TC1-expansion pattern = total B12 > 600 pg/mL with share < 30%; sensitivity exclusion. |
| C3/C2 ratio (DBS) | Propionylcarnitine (C3) ÷ acetylcarnitine (C2) | C3 rises when propionyl-CoA backs up behind a B12-short methylmalonyl-CoA mutase. Dividing by C2 corrects for carnitine status and for the amount of blood in the spot. | External anchor for the mitochondrial arm; enters neither index. |
| Log–log model and projected tHcy | ln tHcy = 4.30 − 0.42·ln HoloTC − 0.07·ln folate (HoloTC in pmol/L, folate in ng/mL) | Describes how tHcy changes with each vitamin. MDR implies coefficients of −1 and −1; the fitted values show how far that holds. | Tests the functional form of MDR; projects tHcy for participants with low cofactor supply, within the observed range only. |

All formulas are implemented in Supplementary Workbook S2. ln, natural logarithm.

### 2.4 Treatment of mathematical coupling

A ratio correlates with its own numerator, and two ratios built from common components correlate with each other, even when the components are unrelated [17–19]. The analysis was therefore organised in four tiers, from weakest to strongest evidence:

- **Tier 1 — no circular claims**. MDR was not used to predict or explain tHcy. The MDR–tHcy correlation is reported only to quantify coupling: each participant’s tHcy was retained while HoloTC × folate was randomly reassigned (5,000 permutations), giving the correlation produced by arithmetic alone.
- **Tier 2 — the hypothesis without shared terms**. The biochemical premise of MDR, that tHcy rises as combined cofactor supply falls, was tested as tHcy against HoloTC × folate, which share no term. The functional form was tested by regressing log tHcy on log HoloTC and log folate; MDR implies coefficients of −1 and −1.
- **Tier 3 — agreement with cB12 against a shared-term baseline**. MDR and cB12 share tHcy and HoloTC. Their observed agreement was compared with the agreement obtained when tHcy, HoloTC, folate and B12 were each permuted independently (5,000 permutations) and both indices recalculated, so that only the arithmetic link remained.
- **Tier 4 — external anchors**. Both indices were correlated with C3/C2 (all 55) and urinary MMA (all 55; results below the limit of detection read as negative), neither of which enters MDR or the three-marker cB12. Total B12, HoloTC × folate and tHcy alone were included as reference predictors. C4DC was examined but not used as an anchor (Section 4.4).

### 2.5 Statistics

Continuous variables are median [interquartile range] and were compared across groups by Kruskal–Wallis test. Associations are Spearman ρ with 95% confidence intervals by Fisher z transformation with the Bonett–Wright standard error [22]. The difference in |ρ| between MDR and cB12 for the same anchor was estimated by bootstrap (4,000 resamples, percentile interval). Agreement of quartile classification was summarised by linearly weighted κ. Sensitivity analyses excluded (a) the participant with total B12 above the 1000 pmol/L limit of the cB12 derivation set [6], (b) the seven HoloTC values obtained after dilution (>128 pmol/L), and (c) eight participants with a haptocorrin (TC1)-expansion pattern (total B12 >600 pg/mL with HoloTC <30% of total B12, molar). Because both variables in Figures 2 and 3 carry measurement error, the fitted lines are reduced major axis (geometric mean) fits rather than least-squares fits: on log_10_ scales, slope = sign(r) × SDy ÷ SDx and intercept = 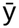 − slope × 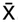, with 95% intervals from 4,000 bootstrap resamples. Analyses used Python 3 (SciPy, statsmodels); two-sided p < 0.05. Urinary MMA results below the limit of detection, whether reported as not detected or as a value below 2.46 mmol/mol creatinine, were read as negative for MMA: they are censored, not missing, and were given the lowest rank, tied, in all rank-based analyses. Two alternative analyses are reported for comparison: censoring only the results reported as not detected, and a complete-case analysis of the 32 reported values. Group comparisons are descriptive; no analysis targeted AMI discrimination.

**Figure 1.**
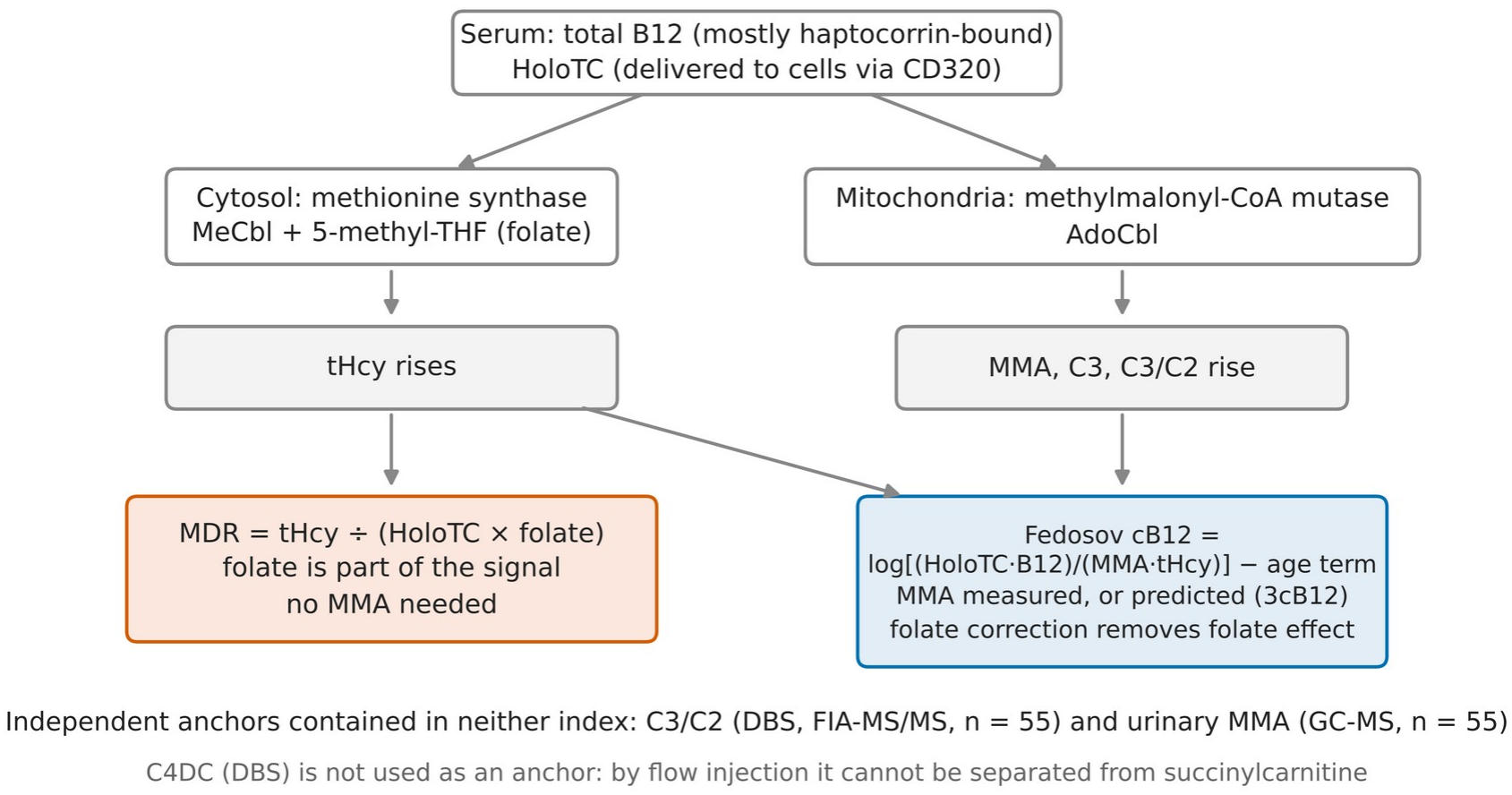
Concept. HoloTC delivers cobalamin to both cobalamin-dependent enzymes. MDR combines the cytosolic functional end-point (tHcy) with the supply of both methionine-synthase co-substrates (HoloTC and folate) and keeps folate as part of the signal. The Fedosov indicator combines supply (HoloTC, total B12) with both functional end-points (MMA, tHcy), uses predicted MMA when MMA is not measured, and removes the folate effect when folate is low. C3/C2 and urinary MMA enter neither index and serve as independent anchors.

**Figure 2.**
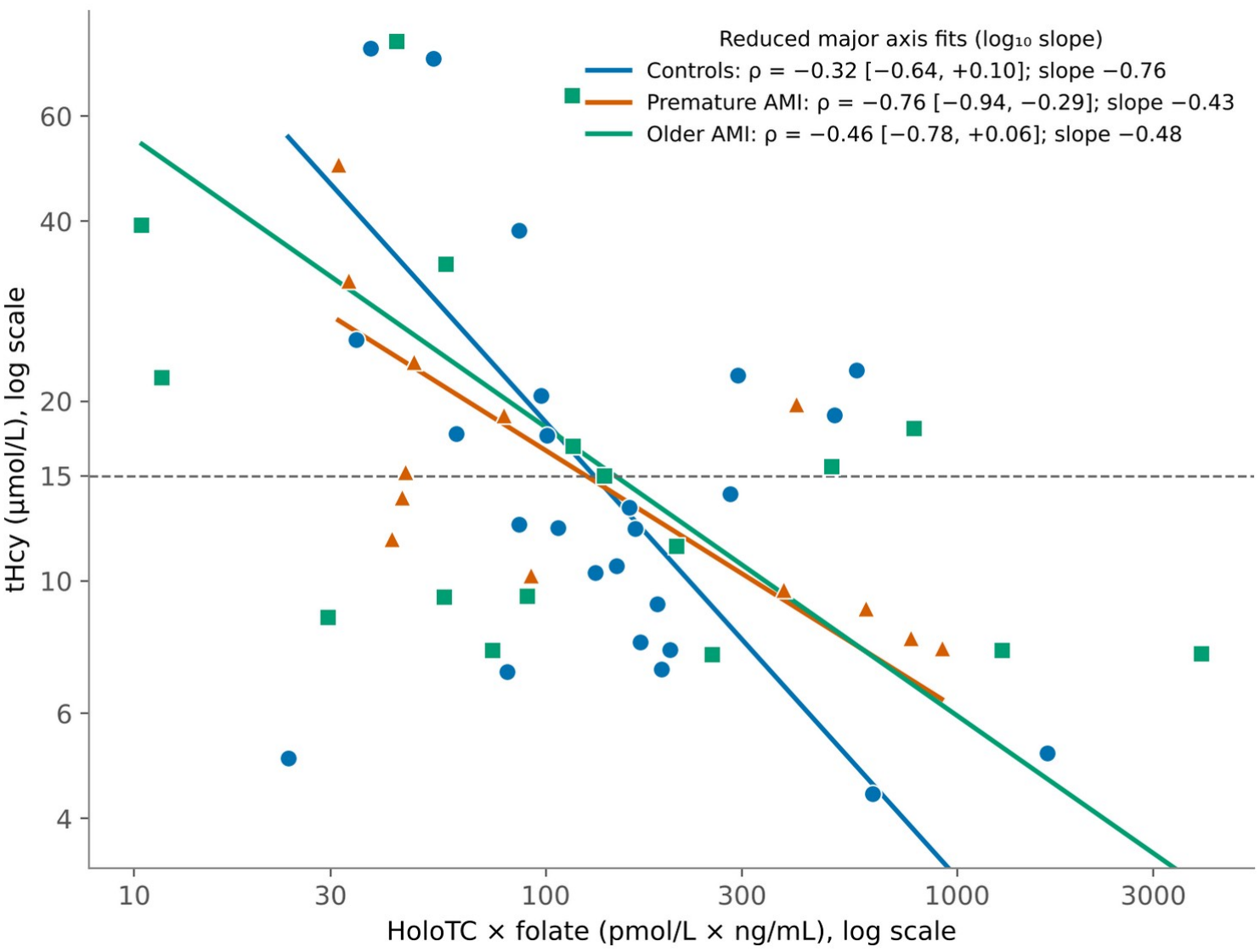
The MDR premise tested without shared terms. tHcy against HoloTC × folate (log–log) for controls, premature AMI and older AMI, with reduced major axis lines (both axes carry measurement error); the key gives each group’s log_10_ slope. The reduced major axis line is unstable when the correlation is weak, as in controls. Neither axis contains the other. Spearman ρ [95% CI] for each group is given in the key; the dashed line marks tHcy 15 µmol/L.

**Figure 3.**
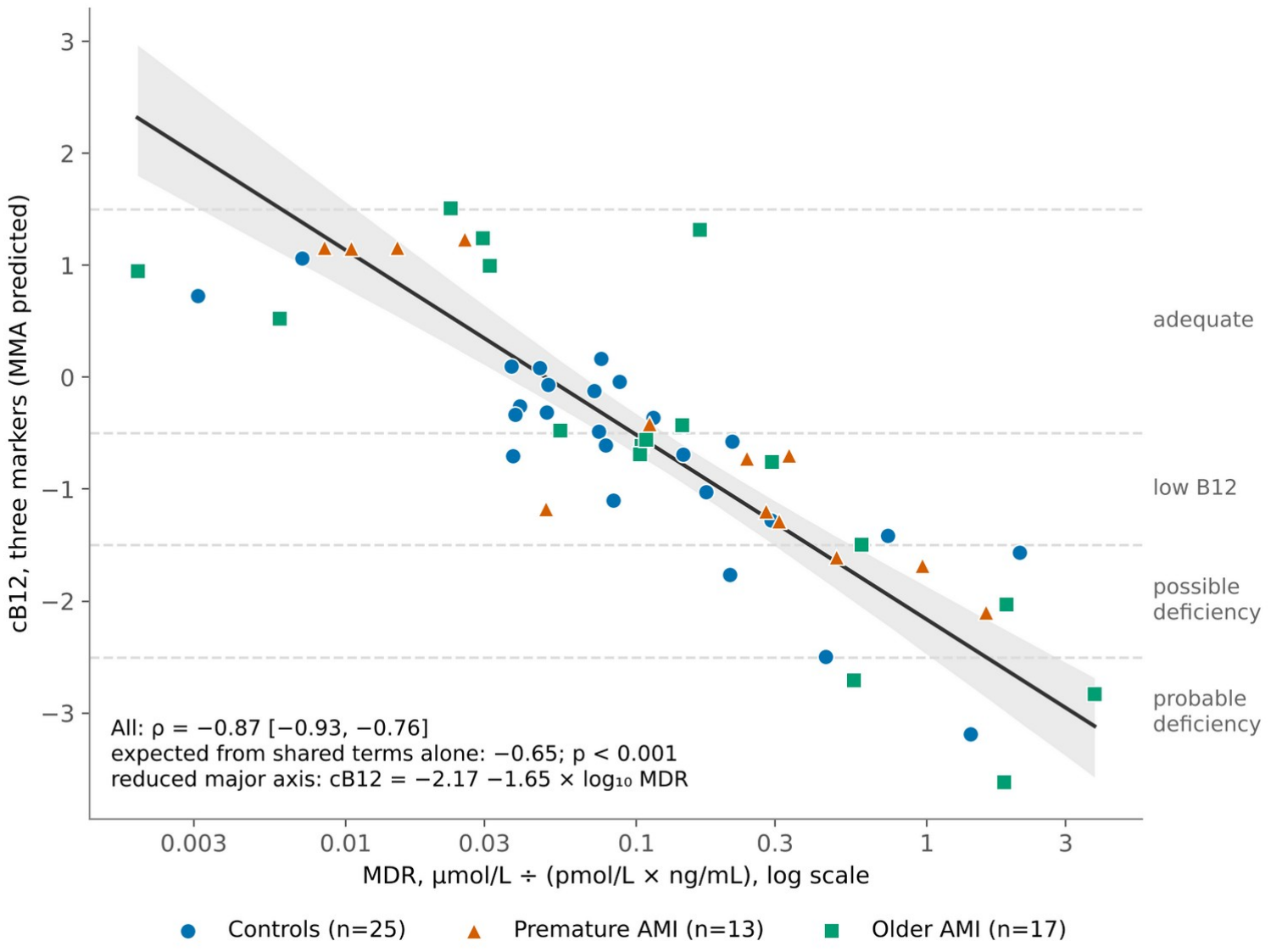
MDR against the Fedosov three-marker indicator. cB12 calculated with MMA predicted (Fedosov 2015, Table 1 entry 5) against MDR (log scale) for all 55 participants. Dashed lines mark Fedosov’s category boundaries. The annotation gives the observed Spearman ρ and the correlation expected from shared components alone. The solid line is the reduced major axis fit for all participants, with its bootstrap 95% band.

## 3. Results

### 3.1 Participants and cobalamin–folate status

Median age was 35, 39 and 55 years in controls, premature AMI and older AMI (Table 1). Deficiency was common in every group: overall, 44% had tHcy >15 µmol/L, 55% total B12 <211 pg/mL, 44% HoloTC <35 pmol/L and 49% folate <3.1 ng/mL; 39 participants (71%) had folate <10 nmol/L and therefore qualified for Fedosov’s folate correction. Neither MDR (median 0.078, 0.239 and 0.108; p = 0.81) nor cB12 (median −0.48, −0.72 and −0.56; p = 0.96) differed between groups.

By the three-marker cB12, 29 of 55 participants (53%) fell below Fedosov’s general cut-point of −0.5: 4 probable deficiency, 7 possible deficiency and 18 low B12 (Table 2). The folate correction moved five participants above −0.5 (24 of 55 below). The three-marker cB12 and the DBS-surrogate four-marker cB12 were nearly interchangeable (ρ = 0.955), so the C4DC signal added little to the predicted MMA.

**Table 2.** Fedosov categories of B12 status.

| **Category (cB12)** | **Controls** | **Premature AMI** | **Older AMI** | **All** |
|---|---|---|---|---|
| Probable deficiency (< −2.5) | 1 | 0 | 3 | 4 |
| Possible deficiency (−2.5 to −1.5) | 3 | 3 | 1 | 7 |
| Low B12 (−1.5 to −0.5) | 8 | 5 | 5 | 18 |
| Adequate (−0.5 to 1.5) | 13 | 5 | 7 | 25 |
| Elevated (> 1.5) | 0 | 0 | 1 | 1 |
| Below −0.5, three markers | 12 (48%) | 8 (62%) | 9 (53%) | 29 (53%) |
| Below −0.5, folate-corrected | 11 (44%) | 6 (46%) | 7 (41%) | 24 (44%) |

Three-marker cB12 with MMA predicted (Fedosov 2015, Table 1 entry 5).

### 3.2 The MDR hypothesis without shared terms (Tier 2)

tHcy correlated inversely with the cofactor product HoloTC × folate across all participants (ρ = −0.43 [−0.64, −0.18], p < 0.001) and most strongly in premature AMI (ρ = −0.76 [−0.94, −0.29], p = 0.002) (Figure 2). Among single markers, total B12 showed the strongest correlation with tHcy (ρ = −0.57 overall; −0.80 in premature AMI), followed by HoloTC (−0.48); folate correlated with tHcy only in premature AMI (−0.63). Among the vitamins themselves, total B12 and HoloTC were closely correlated (ρ = +0.76), yet they classified 16 of 55 participants (29%) differently (total B12 <211 pg/mL; HoloTC <35 pmol/L). Folate was nearly independent of total B12 (ρ = +0.12) and only weakly related to HoloTC (ρ = +0.29), except in premature AMI, where HoloTC and folate fell together (ρ = +0.55, p = 0.050). In the log–log model, log tHcy fell by 0.42 [0.21, 0.62] per unit log HoloTC, while folate added no independent information (−0.07 [−0.30, 0.16]; R^2^ = 0.27). The coefficients predicted by the MDR formula (−1 and −1) were rejected (F = 63.4, p < 0.001), and there was no significant HoloTC × folate interaction (p = 0.17). Least squares understates a slope when the predictor carries error. A reduced major axis fit, which allows for error in both variables, gave a steeper overall slope of log tHcy on log(HoloTC × folate), −0.57 [−0.72, −0.43] against −0.26 by least squares, but still short of the −1 implied by MDR (Figure 2).

### 3.3 Coupling between MDR and tHcy (Tier 1)

MDR correlated with tHcy (ρ = 0.69 overall; Pearson r = 0.955 and ρ = 0.885 in premature AMI). Permutation showed that arithmetic alone produces ρ = 0.46 overall and 0.42 in premature AMI. In controls the observed correlation (0.60) did not exceed the arithmetic expectation (0.57; p = 0.41) (Supplementary Figure S1A). These figures quantify coupling; they are not evidence that MDR predicts tHcy.

### 3.4 Agreement between MDR and cB12 (Tier 3)

MDR and the three-marker cB12 were strongly and inversely correlated in every group (Table 3; Figure 3). Across all participants ρ = −0.87 [−0.93, −0.76], against −0.65 expected from shared terms alone (p < 0.001; Supplementary Figure S1B). The excess over the baseline was significant in premature AMI (−0.87 vs −0.60; p = 0.023), borderline in older AMI (p = 0.063) and absent in controls (p = 0.16). Agreement with the folate-corrected cB12 was lower (−0.81), as expected after removal of the folate signal that MDR retains, but its excess over the baseline (−0.54) was larger. Classified by quartiles, MDR and cB12 placed 71% of participants in the same quartile and 96% within one quartile (weighted κ = 0.74).

**Table 3.** MDR against tHcy and against the Fedosov indicator, with shared-term baselines.

| **Comparison** | **Group (n)** | **Observed ρ [95% CI]** | **Baseline from shared terms** | **p for excess** |
|---|---|---|---|---|
| § Tier 1: MDR vs tHcy (coupling) |  |  |  |  |
| MDR vs tHcy | All (55) | +0.69 [0.50, 0.82] | +0.46 | 0.005 |
| MDR vs tHcy | Controls (25) | +0.60 [0.23, 0.82] | +0.57 | 0.41 |
| MDR vs tHcy | Premature AMI (13) | +0.88 [0.58, 0.97] | +0.42 | 0.004 |
| MDR vs tHcy | Older AMI (17) | +0.71 [0.29, 0.90] | +0.39 | 0.039 |
| § Tier 3: MDR vs cB12, three markers |  |  |  |  |
| MDR vs cB12 | All (55) | −0.87 [−0.93, −0.76] | −0.65 | <0.001 |
| MDR vs cB12 | Controls (25) | −0.80 [−0.92, −0.55] | −0.72 | 0.16 |
| MDR vs cB12 | Premature AMI (13) | −0.87 [−0.97, −0.55] | −0.60 | 0.023 |
| MDR vs cB12 | Older AMI (17) | −0.80 [−0.93, −0.45] | −0.59 | 0.063 |
| § Tier 3: MDR-B12 vs cB12, three markers |  |  |  |  |
| MDR-B12 vs cB12 | All (55) | −0.86 [−0.93, −0.76] | −0.63 | <0.001 |
| § Tier 3: MDR vs cB12, folate-corrected |  |  |  |  |
| MDR vs cB12f | All (55) | −0.81 [−0.89, −0.67] | −0.54 | <0.001 |
| MDR vs cB12f | Premature AMI (13) | −0.83 [−0.96, −0.44] | −0.52 | 0.026 |
| MDR vs cB12f | Older AMI (17) | −0.75 [−0.92, −0.37] | −0.49 | 0.028 |

Spearman ρ. Baseline = median correlation after independent permutation of the components (5,000 permutations); p = proportion of permutations at least as extreme as observed.

### 3.5 External anchors: the mitochondrial arm (Tier 4)

Against the C3/C2 ratio, MDR (ρ = +0.43 [0.18, 0.63]) and the three-marker cB12 (ρ = −0.42 [−0.62, −0.16]) performed equally; the bootstrap difference in |ρ| was +0.01 [−0.10, 0.13] (Table 4; Figure 4). The association was present in older AMI and at trend level in premature AMI, and absent in controls. Against urinary MMA in all 55, with results below the limit of detection read as negative, both indices tracked MMA and cB12 did modestly better (ρ = +0.46 [0.21, 0.65] vs −0.56 [−0.73, −0.33]; difference in |ρ| −0.11 [−0.23, −0.01]), with the strongest associations in older AMI (cB12 −0.82; MDR +0.74). Total B12 alone matched both composites against C3/C2 (−0.44) and gave −0.49 against urinary MMA. Participants without detectable MMA had better cobalamin status than those with detectable MMA (median tHcy 10.3 vs 21.9 µmol/L; total B12 226 vs 117 pg/mL; cB12 −0.32 vs −1.50; all p < 0.001). The conclusions did not depend on how undetectable results were handled: censoring only the results reported as not detected gave MDR +0.52 and cB12 −0.58, while a complete-case analysis of the 32 reported values, which excludes the participants with the lowest MMA, gave weaker associations (MDR +0.33, cB12 −0.53, total B12 −0.59).

**Figure 4.**
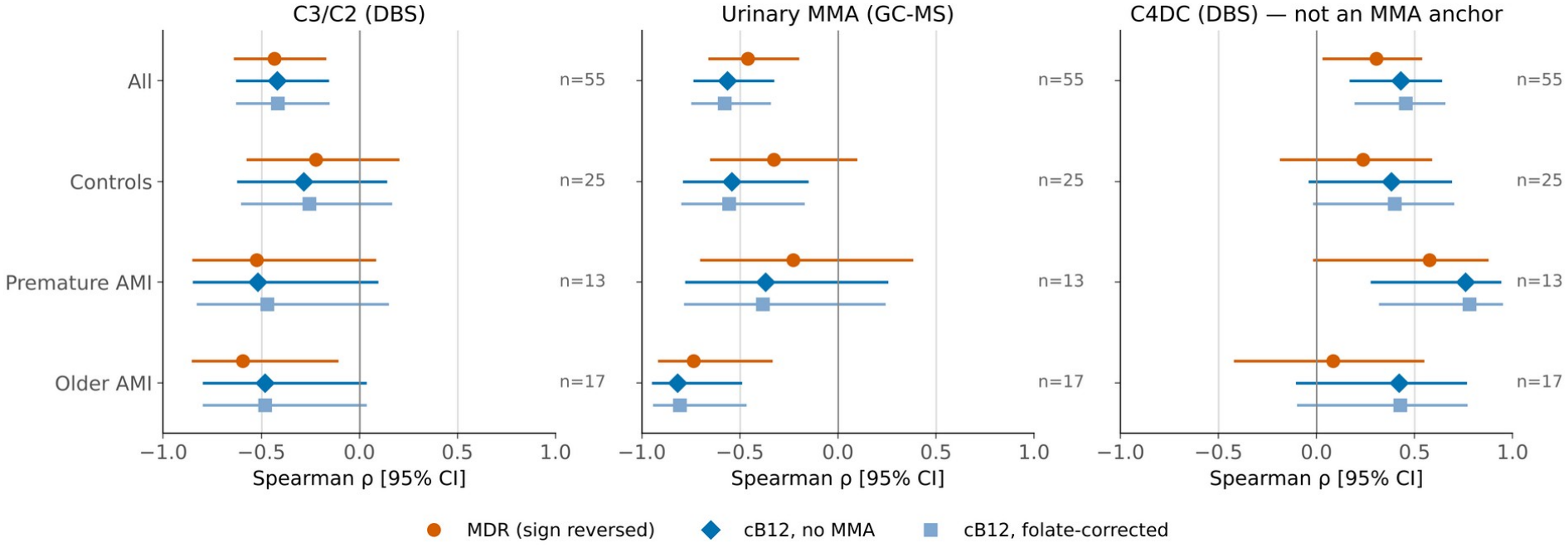
External anchors. Spearman ρ [95% CI] of MDR (sign reversed, so that both indices point the same way), three-marker cB12 and folate-corrected cB12 against the DBS C3/C2 ratio, urinary MMA by GC-MS and the DBS C4DC signal, overall and by group; n is shown for each row. Urinary MMA: all participants, with results below the limit of detection read as negative. C4DC runs in the direction opposite to that expected for MMA and is shown for interpretation only.

**Table 4.** MDR, cB12 and single markers against mitochondrial-arm markers (Spearman ρ)

| **Anchor** | **Group (n)** | **MDR-HoloTC** | **MDR-B12** | **tHcy ÷ HoloTC** | **cB12 (3 markers)** | **cB12 folate-corr.** | **tHcy** | **Total B12** | **HoloTC × folate** |
|---|---|---|---|---|---|---|---|---|---|
| C3/C2 | All (55) | +0.43** | +0.42** | +0.45** | −0.42** | −0.42** | +0.34* | −0.44** | −0.40** |
| C3/C2 | Controls (25) | +0.22 | +0.23 | +0.25 | −0.29 | −0.26 | +0.13 | −0.33 | −0.18 |
| C3/C2 | Premature AMI (13) | +0.53 | +0.57* | +0.47 | −0.52 | −0.47 | +0.47 | −0.53 | −0.60* |
| C3/C2 | Older AMI (17) | +0.59* | +0.54* | +0.65** | −0.48 | −0.48 | +0.60* | −0.44 | −0.59* |
| Urinary MMA | All (55) | +0.46*** | +0.48*** | +0.52*** | −0.56*** | −0.58*** | +0.54*** | −0.49*** | −0.30* |
| Urinary MMA | Controls (25) | +0.33 | +0.43* | +0.54** | −0.54** | −0.56** | +0.64** | −0.38 | −0.15 |
| Urinary MMA | Premature AMI (13) | +0.23 | +0.26 | +0.21 | −0.37 | −0.38 | +0.16 | −0.32 | −0.12 |
| Urinary MMA | Older AMI (17) | +0.74** | +0.71** | +0.77*** | −0.82*** | −0.81*** | +0.67** | −0.80*** | −0.63** |
| C4DC (DBS)<sup>a</sup> | All (55) | −0.30* | −0.30* | −0.40** | +0.43** | +0.45** | −0.22 | +0.39** | +0.29* |
| C4DC (DBS)<sup>a</sup> | Premature AMI (13) | −0.58* | −0.57* | −0.81** | +0.76** | +0.78** | −0.59* | +0.76** | +0.56* |

\* p < 0.05, \*\* p < 0.01, \*\*\* p < 0.001 (unadjusted). High MDR and low cB12 both indicate poor status, so their signs are opposite. <sup>a</sup> Not a valid MMA anchor: the direction is opposite to that expected for MMA (Section 4.4). MDR-B12: MDR with total B12 in place of HoloTC; tHcy ÷ HoloTC: MDR without folate (Box 1). Urinary MMA: all participants, results below the limit of detection read as negative.

The C4DC signal behaved opposite to an MMA marker. It correlated positively with the three-marker cB12, which contains no C4DC (ρ = +0.43 overall; +0.76 in premature AMI) and not at all with C3/C2 (ρ = −0.03). Its correlation with urinary MMA (ρ = −0.26 in all 55; −0.46 among the 32 reported values) is reported for completeness only and is not interpreted: it pairs an unresolved signal that is mostly succinylcarnitine with a chromatographically specific measurement (Section 4.4).

#### What the folate and HoloTC terms add

The folate-free core of MDR, tHcy ÷ HoloTC, correlated with MDR at ρ = +0.92 [0.85, 0.96] and did at least as well against the external anchors (C3/C2 +0.45 [0.20, 0.65]; urinary MMA +0.52 [0.28, 0.70]). Replacing HoloTC with total B12 gave MDR-B12, which correlated with MDR at +0.91 [0.83, 0.95], agreed with cB12 to the same degree (−0.86 [−0.93, −0.76]; shared-term baseline −0.63, against −0.65 for MDR-HoloTC; p < 0.001 for both; Table 3) and performed as well against C3/C2 (+0.42 [0.16, 0.62]) and against urinary MMA (+0.48 [0.23, 0.67]). tHcy correlated with total B12 × folate at −0.49 [−0.68, −0.24] overall and −0.85 [−0.96, −0.49] in premature AMI, slightly more strongly than with HoloTC × folate. Within groups the three forms behaved alike against C3/C2 and urinary MMA (Table 4); tHcy ÷ HoloTC tracked the C4DC signal most strongly (premature AMI −0.81), consistent with that signal rising with B12 status (Section 4.4).

### 3.6 Sensitivity analyses

Excluding the participant above the cB12 derivation limit for total B12, the seven HoloTC values obtained after dilution, or the eight participants with the TC1-expansion pattern changed the MDR–cB12 agreement by no more than 0.01 (Table 5). The C3/C2 associations of both indices remained significant in every scenario; so did the urinary MMA associations (MDR +0.45 to +0.48; cB12 −0.56 to −0.61).

**Table 5.** Sensitivity analyses (Spearman ρ [95% CI])

| **Scenario (n)** | **MDR vs cB12** | **MDR vs C3/C2** | **cB12 vs C3/C2** | **MDR vs urinary MMA** | **cB12 vs urinary MMA** | **tHcy vs HoloTC × folate** |
|---|---|---|---|---|---|---|
| All participants (55) | −0.87 [−0.93, −0.76] | +0.43 [0.18, 0.63] | −0.42 [−0.62, −0.16] | +0.46 [0.21, 0.65] | −0.56 [−0.73, −0.33] | −0.43 [−0.64, −0.18] |
| Total B12 ≤1000 pmol/L (54) | −0.86 [−0.93, −0.75] | +0.48 [0.23, 0.67] | −0.49 [−0.68, −0.24] | +0.45 [0.20, 0.65] | −0.56 [−0.73, −0.32] | −0.46 [−0.66, −0.20] |
| HoloTC not diluted, ≤128 pmol/L (48) | −0.88 [−0.94, −0.77] | +0.41 [0.13, 0.63] | −0.43 [−0.64, −0.15] | +0.48 [0.22, 0.68] | −0.61 [−0.77, −0.37] | −0.43 [−0.64, −0.15] |
| TC1-expansion pattern excluded (47) | −0.87 [−0.93, −0.76] | +0.36 [0.08, 0.60] | −0.38 [−0.61, −0.10] | +0.47 [0.20, 0.68] | −0.60 [−0.77, −0.35] | −0.42 [−0.64, −0.14] |

Urinary MMA analyses include every participant in each scenario, with results below the limit of detection read as negative.

### 3.7 Combined cofactor depletion and normal tHcy with low cofactor supply

Seven of 13 premature AMI patients (54%) had both low HoloTC (<35 pmol/L) and low folate (<3.1 ng/mL), against 4 of 25 controls (16%; Fisher p = 0.024) and 6 of 17 older AMI patients (35%). The log–log model of Section 3.2 was then used to project the tHcy expected from each participant’s HoloTC and folate, within the observed range of both vitamins. Of the 31 participants with tHcy ≤15 µmol/L, seven had HoloTC × folate below the control 25th percentile (86 pmol/L × ng/mL). For six of them the model projected tHcy above 15 µmol/L (15.2–23.4), although measured tHcy was 5.1–13.8 µmol/L (Table 6). The seventh (OMI-15) had abundant HoloTC but near-absent folate, an isolated folate deficit that the HoloTC-dominated model does not capture.

**Table 6.** Participants with normal tHcy but low cofactor supply: measured and projected tHcy.

| **ID** | **Group** | **Measured tHcy (µmol/L)** | **HoloTC (pmol/L)** | **Folate (ng/mL)** | **Total B12 (pg/mL)** | **HoloTC × folate** | **Projected tHcy (µmol/L)** |
|---|---|---|---|---|---|---|---|
| C-07 | Control | 5.1 | 14.8 | 1.6 | 185 | 24 | 23.4 |
| C-10 | Control | 7.0 | 40.2 | 2.0 | 243 | 80 | 15.2 |
| YMI-04 | Premature AMI | 11.8 | 16.9 | 2.5 | 128 | 42 | 21.5 |
| YMI-09 | Premature AMI | 13.8 | 19.4 | 2.3 | 113 | 45 | 20.4 |
| OMI-10 | Older AMI | 8.7 | 14.1 | 2.1 | 235 | 30 | 23.4 |
| OMI-14 | Older AMI | 7.7 | 25.6 | 2.9 | 129 | 74 | 17.9 |
| OMI-15 | Older AMI | 9.4 | 142.0 | 0.4 | 1020 | 57 | 10.0 |

Low cofactor supply: HoloTC × folate below the control 25th percentile. Projection from log tHcy = 4.30 − 0.42 log HoloTC − 0.07 log folate (natural logarithms; unrounded coefficients), applied within the observed range only. Hypothesis-generating; not validated in an independent sample.

## 4. Discussion

### 4.1 Principal findings

This pilot study proposes the Methylation Deficit Ratio as an MMA-free, folate-inclusive index of combined cofactor pressure on methionine synthase, and evaluates it with an explicit account of mathematical coupling. Three findings support the concept. First, the premise of MDR holds without shared terms: tHcy falls as the combined supply HoloTC × folate rises, most clearly in premature AMI (ρ = −0.76). Second, MDR ranks participants much as the published Fedosov indicator does, beyond the agreement their shared components produce (ρ = −0.87 against a baseline of −0.65), with 71% exact quartile agreement. Third, MDR reaches the mitochondrial arm as well as cB12 does when judged by C3/C2, and tracks urinary MMA, although it contains no MMA term. Three findings limit it: the formula’s implied proportionality is not supported (coefficients −0.42 and −0.07, not −1 and −1); MDR does not outperform cB12 against either anchor; and total B12 alone performs as well as either composite against C3/C2 in a cohort of this size. This agrees with a laboratory study of 11,833 samples in which total B12 detected deficiency defined by the four-marker cB12 almost as well as HoloTC did (area under the curve 0.90 vs 0.92) [23].

### 4.2 MDR and cB12: one family, two questions

MDR and cB12 belong to the same family of ratio indices: each divides a supply term by a functional term on a logarithmic or multiplicative scale [6–8]. They answer different questions. cB12 asks whether a person is B12-deficient; it therefore includes total B12 and MMA, which are specific to cobalamin, and its 2015 folate correction deliberately removes the folate-driven part of tHcy [6]. MDR asks how much remethylation pressure arises from the combined supply of both co-substrates; it therefore includes folate and excludes MMA, which reports the mitochondrial enzyme. The lower agreement of MDR with folate-corrected than with uncorrected cB12 (−0.81 vs −0.87) is the expected footprint of that difference. In a population where 71% have serum folate below 10 nmol/L, the two questions diverge, and the folate-inclusive index has a distinct use. The practical advantage of MDR is that it requires no MMA, which few Indian laboratories measure; the three-marker cB12 shares that advantage, and we recommend reporting both. All eight participants with the haptocorrin (TC1)-expansion pattern had AMI, most likely because activated granulocytes release haptocorrin in the acute phase [24]. Haptocorrin-bound cobalamin, about 70–80% of the total, is replaced slowly, over days, whereas HoloTC is cleared within hours, so a haptocorrin surge can raise total B12 without improving cellular supply. In acute patients total B12 can therefore overstate the cobalamin available to cells, which is one reason MDR is built on HoloTC rather than total B12. HoloTC has its own weaknesses, however. It is rarely measured in some countries, including the USA, and in young, healthy people a low HoloTC may reflect rapid receptor-mediated uptake rather than deficiency. Antibody-bound transcobalamin (macro-TC) exists in reversible equilibrium with free HoloTC and slows its clearance, so HoloTC can be raised without any gain in cellular supply [25]. Total B12 is less affected by either. Here an MDR built on total B12 behaved almost identically to the HoloTC form (ρ = 0.91), and both forms should be reported in further work.

#### Overlap with the two-marker cB12

Without its folate term, MDR reduces to tHcy ÷ HoloTC, the inverse of the ratio on which Fedosov’s two-marker indicator (2cB12) is built [6]. In these data the two were nearly interchangeable (ρ = 0.92), and the folate-free ratio did as well against C3/C2 and urinary MMA. That is partly expected: both anchors report the folate-independent mitochondrial arm, and cannot show what folate adds. But it means that, in its present form, the originality of MDR rests on one added term, and it could fairly be described as a folate-weighted 2cB12. An index of methylation capacity should instead be judged against a methylation end-point and should include the other inputs to remethylation: betaine, and its precursor choline, which remethylate homocysteine through betaine–homocysteine methyltransferase independently of folate and B12, and which are significant determinants of tHcy particularly when folate is low; methionine; and the S-adenosylmethionine/S-adenosylhomocysteine (SAM/SAH) ratio as the read-out of methylation capacity [26,27]. We therefore regard the present MDR as the core of such an index, to be extended and re-weighted where these analytes can be measured, at a cost that must remain acceptable for routine use. Its log form, the Methylation Index, can take such terms as further weighted components.

#### Total B12 against the composites

Table 7 brings the comparison together. Against C3/C2, total B12 alone did as well as any composite. Against urinary MMA, cB12, tHcy and tHcy ÷ HoloTC did somewhat better (ρ 0.52 to 0.56 in absolute value) than total B12 (−0.49) and MDR (+0.46), and HoloTC × folate was the weakest (−0.30). Total B12 agreed with cB12 most closely beyond its shared term (+0.89 against a baseline of +0.57). None of this shows what MDR adds. Both anchors report methylmalonyl-CoA mutase, which does not use folate, so a folate term can only add noise against them; total B12 is a single measurement, whereas every ratio carries the analytical error of three assays; and cB12 was built to classify cobalamin status, which is what these anchors read. They cannot show what MDR was built to measure. Two conclusions follow. First, total B12 should remain the first-line marker of cobalamin status, and nothing here argues for replacing it; where the two cobalamin terms differ, MDR-B12 did at least as well as MDR-HoloTC. Second, MDR can be justified only as a complement: an index of residual remethylation pressure in people whose tHcy is raised although total B12 and folate lie in the reference range, a group that total B12 cannot explain by definition. Whether it does so must be tested against a methylation end-point (SAM/SAH) and against incident hyperhomocysteinaemia, not against further mitochondrial markers.

**Table 7.** Indices and single markers compared: agreement with cB12 beyond shared terms, and with the mitochondrial anchors (all participants)

| **Index or marker** | **Components** | **Folate** | **ρ with cB12 [95% CI]** | **Shared-term baseline** | **ρ C3/C2 (n = 55)** | **ρ urinary MMA (n = 55)** |
|---|---|---|---|---|---|---|
| MDR-HoloTC | tHcy, HoloTC, folate | Yes | −0.87 [−0.93, −0.76] | −0.65 | +0.43** | +0.46*** |
| MDR-B12 | tHcy, total B12, folate | Yes | −0.86 [−0.93, −0.76] | −0.63 | +0.42** | +0.48*** |
| tHcy ÷ HoloTC (basis of 2cB12) | tHcy, HoloTC | No | −0.96 [−0.98, −0.93] | −0.78 | +0.45** | +0.52*** |
| HoloTC × folate | HoloTC, folate | Yes | +0.74 [0.57, 0.85] | +0.46 | −0.40** | −0.30* |
| tHcy | — | No | −0.73 [−0.84, −0.55] | −0.48 | +0.34* | +0.54*** |
| HoloTC | — | No | +0.90 [0.82, 0.95] | +0.60 | −0.40** | −0.46*** |
| Total B12 | — | No | +0.89 [0.80, 0.94] | +0.57 | −0.44** | −0.49*** |
| cB12 (3 markers) | tHcy, HoloTC, total B12, predicted MMA, age | No | — | — | −0.42** | −0.56*** |

Spearman ρ. Baseline: median ρ after independent permutation of tHcy, HoloTC, folate, total B12 and age (5,000 permutations); every observed agreement with cB12 exceeded its baseline (p ≤ 0.002). Indices that rise with poor status correlate positively with C3/C2 and urinary MMA; those that rise with good status correlate negatively. The Methylation Index (MI = −log<sub>10</sub> MDR-HoloTC) has the correlations of MDR-HoloTC with the sign reversed and is not listed separately. Urinary MMA: all participants, results below the limit of detection read as negative. \* p < 0.05, \*\* p < 0.01, \*\*\* p < 0.001 (unadjusted).

#### Older AMI

The association with urinary MMA was strongest in older AMI (n = 17), where every supply marker, not only the composites, tracked MMA (total B12 ρ = −0.80, HoloTC −0.74, cB12 −0.82, MDR-HoloTC +0.74; all p ≤ 0.001). This group had the widest spread of B12 status, including three of the four participants with probable deficiency by cB12, and the highest detected MMA. Most controls and premature AMI participants were tied below the limit of detection, which weakens rank correlation. The subgroup correlations did not differ significantly from those in controls (all p ≥ 0.07), so this is a pattern, not evidence that any index works better in older people.

The obligate partnership of the two co-substrates is visible in these data. Methylcobalamin and 5-methyltetrahydrofolate act together in the methionine synthase reaction, and when both pools are low a small further fall in either can raise tHcy sharply. Combined depletion of HoloTC and folate was over three times as common in premature AMI as in controls (Section 3.7), consistent with the stronger cofactor–tHcy correlations in that group. The projection in Table 6 points to a related idea: some people may hold tHcy within the reference range despite low combined supply, perhaps through betaine-dependent remethylation, transsulphuration or the acute-phase fall in tHcy, and may be at risk of overt hyperhomocysteinaemia under added stress. With seven individuals and an untested model, this is a hypothesis for prospective work, not a finding. It is also the clearest argument for reading MDR or the cofactor product alongside tHcy rather than in place of it.

### 4.3 Coupling: what is and is not claimed

Spurious correlation between ratios that share a term was described by Pearson in 1897 and is a recurring error in physiology and laboratory medicine [17–19]. MDR correlated with tHcy at r = 0.955 in premature AMI, but in controls that correlation was no larger than arithmetic alone produces; because MDR contains tHcy in its numerator, it is quantified here only as a coupling baseline and is not treated as evidence of performance. The present claims rest on tests that coupling cannot generate: the tHcy–cofactor product relationship, the excess of MDR–cB12 agreement over a permutation baseline, and correlations with markers contained in neither index. Even these have limits. The permutation baseline breaks the natural correlation between total B12 and HoloTC (ρ = 0.76 here), so part of the excess agreement reflects that biology rather than a unique property of MDR. The external anchors are the stronger evidence, and on them MDR performs no better than total B12 alone.

### 4.4 Interpreting flow-injection tandem mass spectrometry for B12 markers

Newborn screening programmes now detect acquired B12 deficiency from dried blood spots using C3-derived first-tier markers (C3, C3/C2, C3/methionine) followed by a second-tier, chromatographically separated MMA [9]. The Czech pilot of Stanovský and colleagues illustrates three points relevant to adult studies such as ours [9]. First, their second-tier LC-MS/MS method had to separate MMA from its isomer succinic acid (retention 3.0 vs 1.9 min); flow injection without a column cannot. Our C4DC signal, in which methylmalonylcarnitine and succinylcarnitine share mass and fragment [20], rose with better B12 status and did not track C3/C2, consistent with domination by succinylcarnitine. Serum acylcarnitines likewise rose after B12 repletion in deficient older adults [28], and LC-MS/MS can separate the two C4DC isomers in dried blood spots [29]. GC-MS, by contrast, separates MMA from succinic acid on the column before detection, so the urinary MMA peak is specific; a correlation between the unresolved C4DC signal and urinary MMA therefore has no interpretable meaning. C4DC from flow-injection MS/MS should not substitute for MMA in cB12 or any other index; the three-marker cB12, which predicts MMA from validated equations, is preferable. True MMA has already been measured in adult dried blood spots by LC-MS/MS [30]; to our knowledge, this is the first test of the flow-injection C4DC signal in place of serum MMA in cB12, and the result is negative. Succinylcarnitine is not inert, however: it is formed from succinyl-CoA, the product of the mutase, so a fall in its level could in principle mark reduced mutase flux. In practice the mutase supplies only a small share of succinyl-CoA beside the citric acid cycle; succinylcarnitine also responds to succinyl-CoA ligase activity and may change with myocardial ischaemia, when succinate accumulates; and the flow-injection signal adds methylmalonylcarnitine, which moves the other way. Measuring the two isomers separately [29] and taking the ratio of methylmalonylcarnitine to succinylcarnitine, substrate over product of the same enzyme, would test this directly; mutase failure should raise it from both ends, carnitine status and spot volume should largely cancel, and it can be done on stored dried blood spots. Second, methionine-based screening missed acquired B12 deficiency almost entirely (birth frequency 1:223,000 vs 1:4,228 with C3-based markers) [9], in keeping with the absence of any DBS methionine signal in our data. Third, C3/C2 was a useful but not the most sensitive first-tier marker in that programme [9]; in our adults it was the one acylcarnitine marker that tracked both indices and urinary MMA (ρ = +0.44), which supports its use as an independent anchor. Their cut-offs (C3/C2 >0.3; C3 >3.8 µmol/L) are neonatal and were not applied here.

The same programme defined biochemical B12 deficiency in mothers as at least one low supply marker (total B12 or HoloTC) together with at least one raised functional marker (MMA or tHcy), and used cB12 < −1.5 clinically [9]. Applying the supply-plus-function rule to our participants (total B12 <148 pmol/L or HoloTC <31 pmol/L, with tHcy >15 µmol/L or urinary MMA above the control 90th percentile, results below the limit of detection counted as negative) identified 19 of 55 (35%): 7 controls, 6 premature AMI and 6 older AMI. Eighteen had a three-marker cB12 below −0.5, and the nineteenth −0.48. Because both definitions share markers, this is a consistency check, not validation.

### 4.5 Limitations

- **Size**. With 55 participants, and 13 in the premature AMI group, only large correlations are detectable (|ρ| ≥ 0.71 at n = 13), and group comparisons are descriptive.
- **No serum MMA**. cB12 relied on predicted MMA (Fedosov σ ≈ 0.20 cB12 units for this substitution [6]) and urinary MMA, measured in all, was below the limit of detection in 34 and at or above the limit of quantitation in only 10, which limits its resolution at the low end.
- **Renal function and the range of the reference equations**. Serum creatinine was not available. Impaired renal function raises both tHcy and MMA, and Fedosov’s equations were derived in adults with creatinine ≤100 µmol/L and total B12 ≤1000 pmol/L [6]. Patients with known renal disease were excluded, but unrecognised renal impairment, more likely in older AMI patients, cannot be ruled out and would lower cB12 and raise MDR together. One participant exceeded the B12 limit; excluding that participant did not change the findings.
- **Drugs and malabsorption**. Use of proton-pump inhibitors, H2-receptor blockers and metformin, and gastric causes of malabsorption (atrophic gastritis, Helicobacter pylori, intrinsic-factor antibodies), were not recorded. All are commoner after 50 years and may account for part of the stronger associations in older AMI.
- **Diluted HoloTC values**. Seven HoloTC values above the undiluted measuring range were obtained after dilution, where assay linearity is less well characterised; excluding them did not change the findings.
- **Acute-phase sampling**. AMI patients were sampled 24 to 72 hours after admission; inflammation, leucocytosis and early treatment may alter tHcy, HoloTC and haptocorrin.
- **HoloTC as the cobalamin term**. HoloTC can be raised by antibody-bound transcobalamin [25] and may be low in the young because of rapid cellular uptake; MDR-B12, built on total B12, gave almost the same results here, but the two may diverge in other populations.
- **Overlap with 2cB12**. Without folate, MDR is nearly the same as tHcy ÷ HoloTC (ρ = 0.92); what folate adds has not yet been shown against a methylation-specific end-point.
- **Single centre, cross-sectional**. Whether MDR predicts a future rise in tHcy, or response to supplementation, cannot be addressed by this design.
- **Cut-offs**. Conventional cut-offs (total B12 <211 pg/mL, HoloTC <35 pmol/L) were used. Lower cut-offs have been proposed for young vegetarian Indians [31], so the prevalence of deficiency reported here may be overstated.
- **Marker, not cause**. MDR and its components are offered as markers, not as treatment targets. Genetic (MTHFR) analyses free of publication bias found no excess coronary risk with lifelong higher tHcy [32], and B-vitamin trials that lowered tHcy did not reduce myocardial infarction [33].

### 4.6 Next steps

MDR should now be tested where its claims can fail. We propose a pre-registered evaluation in an independent adult cohort with repeated measurements, with three pre-specified hypotheses: (1) baseline HoloTC × folate, or MDR with exponents re-estimated from these pilot data, predicts incident hyperhomocysteinaemia at follow-up beyond total B12 and baseline tHcy; (2) MDR’s folate term contributes mainly at low folate concentrations, so that MDR and folate-corrected cB12 diverge most in folate-deficient participants; and (3) MDR correlates with chromatographically measured serum or DBS MMA no less strongly than total B12. Fedosov’s validity limits (age ≥18 years, no pregnancy) apply to any comparison with cB12. Older adults are a natural test population, because functional deficiency is commoner after 50; a cohort there should record eGFR (creatinine or cystatin C), medications and markers of gastric atrophy (pepsinogen I/II ratio, gastrin, intrinsic-factor antibodies), so that these causes can be separated from the performance of the index. The mitochondrial arm deserves this attention clinically: plasma MMA predicted myocardial infarction and death in 7,662 patients with coronary heart disease, independently of renal function and B12 status [34]. A [13C]-propionate breath test, which gave a functional B12 cut-off of 144 pmol/L in Indian men [35], is a further MMA-free check of that arm. Any extended index should be tested against plasma SAM/SAH, with betaine, choline and methionine measured alongside where cost allows; and both HoloTC and total B12 forms should be compared, particularly in young cohorts, in whom HoloTC may be low for reasons other than deficiency. Choline deserves particular attention there: it is an essential nutrient, its oxidation to betaine supplies the methyl group for folate-independent remethylation, and women of reproductive age typically consume about 100–150 mg/day less than the adequate intake [27].

## 5. Conclusion

The Methylation Deficit Ratio is a simple, MMA-free index that keeps folate in the assessment of remethylation pressure. In this pilot it ranked participants much as the published Fedosov combined indicator did, beyond what their shared components explain, and it matched cB12 against the C3/C2 ratio. It tracked urinary MMA, slightly less closely than cB12, and its formula is a ranking device rather than a model of enzyme kinetics. MDR merits pre-registered prospective testing, including in older adults with renal function and medication use recorded; it is not ready for clinical use. Flow-injection DBS C4DC should not be used as an MMA surrogate in adults; C3/C2 and urinary MMA were concordant.

## Supporting information

Deidentified supplemental file

## Data Availability

All data produced in the present study are available upon reasonable request to the authors.

## Declarations

### Ethics

Institutional Ethics Committee, Krishna Vishwa Vidyapeeth, Ref. No. KVV/IEC/09/2023, Protocol no. 456/2022-2023.

### Consent

written informed consent from all participants.

### Trial registration

not applicable (observational study).

### Data

Supplementary Workbook S2 contains the de-identified data and all index formulas.

### Author contributions

ANN conceived the MDR index, designed the study and analysis, contributed to the method verification of GC-MS and FIA-MS/MS at LifeCell International, Chennai, where he was formerly laboratory director, and wrote the manuscript; MC recruited participants, collected samples and data, and performed laboratory work; AH supervised MC’s work and the recruitment of patients, and revised the manuscript critically. All authors approved the final version. Use of AI tools: during the preparation of this work the authors used Claude (Anthropic), a large language model, to assist with generating Python code for the statistical analysis, implementing the published index formulas (including cB12), and language editing. The authors independently verified the code, the source equations and all statistical outputs, and take full responsibility for the content of the publication. Acknowledgements: we thank Dr Rohit S and Mr Ramarajan E, LifeCell International, Chennai, for processing the samples. We thank Dr Sergey N. Fedosov (Aarhus, Denmark) for critical comments on the manuscript.

## Figures

**Supplementary Figure S1.**
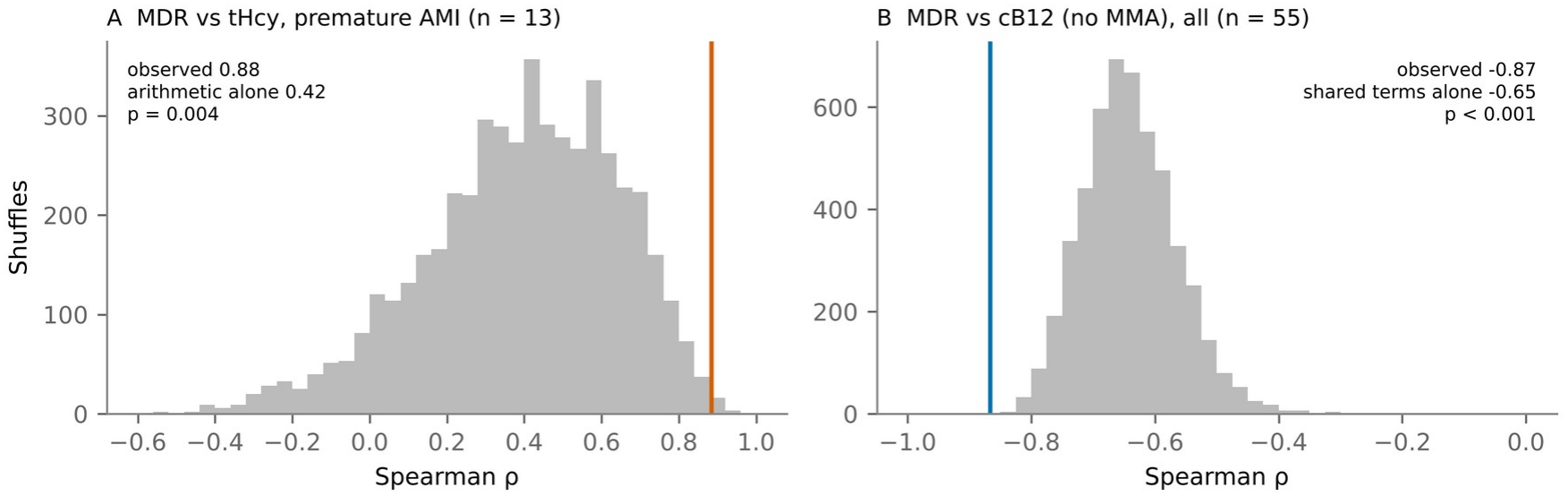
Quantifying mathematical coupling. (A) Distribution of the MDR–tHcy correlation in premature AMI when HoloTC × folate is randomly reassigned (5,000 permutations); the red line is the observed value. (B) Distribution of the MDR–cB12 correlation in all participants when each component is permuted independently; the blue line is the observed value.

